# Automated kinematic scoring of tool-use pantomime gestures in limb apraxia

**DOI:** 10.64898/2026.12.01.26369437

**Authors:** Daanish M. Mulla, Laurel J. Buxbaum, Aaron L. Wong, Jonathan A. Michaels

## Abstract

**Background:** Limb apraxia is a common disorder after left-hemisphere stroke characterized by impaired skilled tool use. Apraxia is commonly assessed using tool pantomime, which involves demonstrating how to use tools without holding them. Pantomime performance is typically scored offline from video by trained coders using binary criteria for hand posture, arm posture and trajectory, and amplitude and timing, but manual scoring is too labor-intensive and coarse for routine clinical care.

**Objective:** To develop and validate a machine learning model predicting manually coded praxis scores and identifying apraxia from 3D upper-limb kinematics across 39 tools.

**Method:** Forty-three chronic left-hemisphere stroke patients (17 with apraxia, 26 without) and 10 healthy controls pantomimed 39 tools with 8 electromagnetic sensors on the ipsilesional left hand and arm, and both shoulders. In a training sample (n = 41), 46 scale-free kinematic features entered an equal blend of a participant-level ridge model summarizing cross-tool movement profiles and 39 tool-specific ridge models.

**Results:** Under training cross-validation, predictions matched manual scores (r = 0.83, MAE = 0.15) and separated stroke patients with versus without apraxia (AUC = 0.91, sensitivity = 0.71, specificity = 0.95). In a held-out test sample (n = 12; 9 stroke, 3 with apraxia), predictions generalized well (r = 0.78, MAE = 0.12, AUC = 0.89; participant-level AUC = 1.00), correctly classifying 8 of 9 stroke patients. Distal hand kinematics carried the largest weights, mirroring manual scores.

**Conclusions:** Tool-pantomime kinematics predict clinical praxis scores in unseen patients, supporting automated, objective apraxia assessment.

## Introduction

Limb apraxia is a common disorder following stroke (and also observed in neurodegenerative and other neurological disorders) characterized by loss of previously acquired skilled actions not adequately accounted for by muscle weakness, sensory loss, abnormal muscle tone, or poor language comprehension^1,2^. A hallmark sign of apraxia is marked difficulty in pantomimed or actual tool use^3^. During such tasks, patients display spatiotemporal movement errors (e.g., incorrect posture, excessive amplitude, irregular timing, or incorrect sequence) despite possessing intact knowledge of task goals and the functional uses of tools^2,4^. Movement errors are commonly traced to a praxis network spanning frontal, parietal, and temporal regions of the left hemisphere, which integrates stored knowledge of tool manipulation with sensorimotor transformations to guide skilled hand and arm actions^3^. Consistent with this left-lateralized organization, apraxia affects upwards of 50% of left-hemisphere stroke patients and is considerably less frequent following right-hemisphere damage^5,6^. Because the praxis network spans a broad cortical territory and integrates multiple cognitive and motor processes, clinical presentation varies substantially across patients depending on lesion location and extent^3^, and reported prevalence varies widely across assessment batteries^1,6,7^. Consequently, apraxia remains an under-recognized disorder whose clinical assessment is not routinely conducted, despite being one of the strongest predictors of poststroke disability in activities of daily living, poorer rehabilitation outcomes, and greater caregiver dependence^7–12^. Accessible, standardized assessments of apraxia are therefore urgently needed to guide neurorehabilitation.

A widely used approach for assessing praxis ability is tool pantomime^13^. During tool pantomiming, individuals demonstrate the use of a pictured tool without holding the item. Removing the physical object eliminates tactile and mechanical feedback from the tool that would otherwise constrain movement, forcing reliance on stored representations of tool use. Correspondingly, patients with apraxia show greater impairments during pantomime than during actual tool use, and often exhibit clear pantomime deficits even when actual object manipulation appears overtly preserved^14,15^. Although brief clinical scales are sometimes scored live, established research protocols evaluate pantomime offline from recorded videos using structured categorical criteria. In one well-validated assessment^14,16,17^, trained coders first judge content (whether the gesture is appropriate for the target tool rather than a substitution of another recognizable gesture), exclude content-error trials, and rate three binary components of gesture quality: (i) hand posture and movement, (ii) arm posture and trajectory, and (iii) movement amplitude and timing^16,18^. Summing non-content scores yields a 0 to 3 rating per item that is averaged across a multi-tool battery to index overall praxis ability. While manual pantomime coding demonstrates high inter-rater reliability^16–18^, maintaining reliability requires extensive coder training, independent double-scoring, and consensus adjudication. This time burden makes manual coding impractical for routine clinical rehabilitation^12^, and in addition, the binary rating scheme can miss subtle gradations in movement quality needed to distinguish borderline deficits or track longitudinal recovery.

Three-dimensional motion capture can quantify continuous spatiotemporal kinematics in apraxia^15,19–23^, yet prior kinematic studies have examined only 1 or 2 gestures and have not predicted clinical praxis scores across a full tool battery. Because tools differ substantially in postural and dynamic demands across the praxis network, performance on one item may not generalize to others, and multi-item batteries provide more reliable estimates of praxis ability^1^. It also remains unknown which kinematic features best distinguish stroke patients with apraxia from those without apraxia across diverse tools. Here, we developed and cross-validated a dual-pathway regularized machine learning model to predict manually coded praxis scores and identify apraxia from 3D upper-limb kinematics across 39 tools, examined standardized model weights to determine which movement features contributed most to prediction, and evaluated out-of-sample generalization on an untouched held-out cohort.

## Methods

### Participants

The study sample consisted of 43 stroke patients with chronic left-hemisphere brain damage (>6 months poststroke; all premorbidly right-handed; age 64.2 ± 10.7 years [range 38–87], 16 females / 27 males, Western Aphasia Battery [WAB] auditory comprehension 9.28 ± 0.90 [range 5.55–10.00 out of 10]), comprising 26 stroke patients without apraxia (63.1 ± 8.0 years, 9 females / 17 males, WAB 9.52 ± 0.57) and 17 stroke patients with apraxia (65.9 ± 14.0 years, 7 females / 10 males, WAB 8.91 ± 1.17), alongside 10 age-range-matched healthy controls (62.1 ± 10.7 years [range 44–75], 5 females / 5 males). This secondary analysis pooled trials across 4 laboratory variants of the tool-pantomime protocol (with 2 stroke patients with apraxia completing 2 separate-day sessions, yielding 55 sessions across the 53 participants). Manual gesture coding for a subset of participants was reported previously^18,24–27^, whereas the kinematic data have not been presented to date. All participants provided written informed consent prior to data collection under procedures approved by the Institutional Review Board of Thomas Jefferson University.

### Tool pantomiming and manual coding

On each trial, participants viewed an image of a tool and demonstrated how they would use it with their ipsilesional left arm as if holding the object (Figure 1A), as is standard in left-hemisphere stroke assessment to minimize confounding from contralesional right-arm weakness or sensory loss. Thirty-nine tools were pantomimed across 2 counterbalanced blocks and video-recorded for offline manual coding. Trained coders rated 4 components as 0 (error) or 1 (acceptable): (i) content (incorrect tool pantomimed, e.g., gesturing scissors when shown a hammer), (ii) hand posture (inaccurate hand configuration or wrist posture), (iii) arm posture and trajectory (incorrect arm positioning or path relative to the body), and (iv) amplitude and timing (grossly diminutive or exaggerated excursion or atypical number of repetitions). Trials with a content error or no scorable left-hand gesture were excluded. When multiple attempts occurred within a trial, coders scored the best attempt. On valid trials, the 3 non-content scores were summed per item (0–3) and averaged across items to index overall praxis ability (Figure 1B). Scores <2.52 (2 standard deviations below the healthy control mean) defined apraxia. Trained coders achieved inter-rater reliability exceeding Cohen κ = 85% on a double-coded subset.

**Figure 1.**
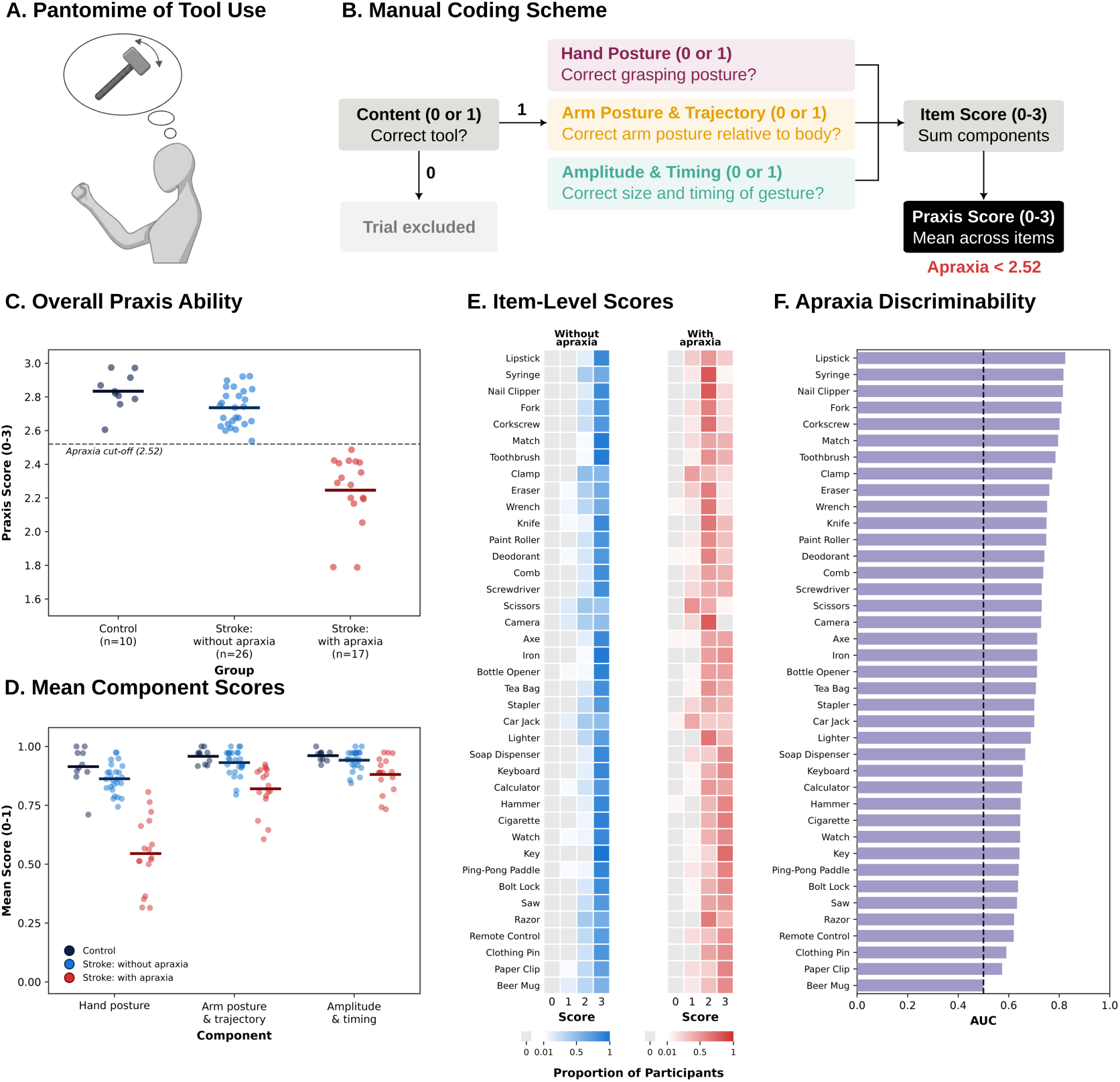
Manually coded praxis performance across the full sample (N = 53). (A) Participants (10 healthy controls, 43 left-hemisphere stroke patients) viewed pictured tools (39 items) and pantomimed their use with the ipsilesional left arm. (B) Offline manual coding scored content, hand posture, arm posture and trajectory, and amplitude and timing (0 = error, 1 = acceptable); non-content components were summed (0–3) on content-valid trials and averaged across items (<2.52 normative apraxia cutoff). Distributions of (C) overall praxis score, (D) component scores, and (E) item-level scores in stroke patients without and with apraxia. (F) Single-item receiver operating characteristic area under the curve (AUC) separating stroke patients with versus without apraxia (n = 43; dashed line = 0.50 chance), ordered identically to (E).

### Kinematics recording and processing

Participants wore 8 six-degree-of-freedom electromagnetic sensors (trakSTAR, Northern Digital Inc.) over the left thumb, index, and middle fingertips, second metacarpophalangeal joint (knuckle), dorsal wrist midpoint, and elbow (olecranon), plus the left and right acromia (effective sampling rate 416.7 Hz). Position trajectories were zero-phase low-pass filtered (2nd-order Butterworth, 10 Hz), resampled to 100 Hz, differentiated via central differences to obtain 3D velocities (48 channels total), and trimmed to movement onset using wrist speed. Within each trial, landmark 3D position and velocity streams were z-scored per axis to capture scale-free multi-joint coordination, velocity synergy angles, directional polarity, and smoothness, while also retaining unstandardized 3D positions normalized by within-trial median wrist-to-knuckle hand length to preserve physical grasp geometry. Both the position and velocity streams were decimated by a factor of 15 to 6.67 Hz (0.15 s interval) prior to feature extraction. From 2,145 possible trials across 55 sessions, 154 trials were excluded during preprocessing (missing/incomplete recordings, within-session repetitions, missing manual entries, or artifacts) and 41 trials were excluded prior to modeling (34 unscorable trials lacking a valid left-hand gesture and 7 content-error trials), leaving 1,950 analyzed trials across the 53 participants (362 control, 924 non-apraxic stroke, 664 apraxic stroke). The full preprocessing and groupwise exclusion details are provided in Supplemental Methods.

### Statistical modeling

Participants were split a priori (80/20 preserving group ratios) into a training set of 41 participants (7 controls; 34 stroke: 20 without apraxia, 14 with apraxia) and an untouched held-out test set of 12 participants (3 controls; 9 stroke: 6 without apraxia, 3 with apraxia). All model validation and calibration were performed strictly within the training set using leave-one-participant-out (LOPO) cross-validation, refitting the entire pipeline on 40 participants per fold to generate out-of-sample predictions for each training participant. A single fixed model trained on all 41 training participants was then evaluated once on the 12 held-out participants. Finally, to examine feature and item weight stability at full sample size, LOPO cross-validation was repeated across all 53 participants. Analyses were conducted in Python 3.11.14.

From each preprocessed trial, we extracted 46 scale-free scalar kinematic features aligned with the manual coding rubric (complete mathematical specifications in Supplemental Methods): 19 hand posture features (hand-length-normalized 3D thumb-index aperture statistics; normalized digit, wrist, and left-shoulder speed correlations; standardized thumb-index, thumb-middle, and middle-wrist distances; thumb-middle aperture change rate and opening/closing counts; and 3D index-knuckle, knuckle-elbow, and thumb-wrist excursion correlations), 13 arm posture and trajectory features (thumb-to-arm relative velocity variability; thumb-shoulder velocity decoupling; 3D arm-hand velocity synergy angles; speed-weighted index movement direction; and vertical-to-horizontal index velocity ratio), 13 movement amplitude and timing features (normalized index path length and workspace ranges; normalized index speed statistics, peak count, autocorrelation peak, and dimensionless jerk; and movement duration), and 1 tool-specific motion feature matched to the item’s primary motion category (rotating/twisting, vertical striking, lifting to face, pressing/poking, pinching, or general translation).

All 46 features entered two parallel L2-regularized ridge regression pathways (regularization parameter α = 10 fixed a priori in both pathways; Figure 2A; Equations S1–S6 in Supplemental Methods). In the participant-level pathway, each participant’s cross-item mean and SD across the 46 features (92 predictors, z-standardized across training participants) predicted overall praxis score. In the item-level pathway, 39 separate ridge regressions (1 per item; 46 z-standardized predictors) predicted item-level scores. Nested 5-fold cross-validation within each training fold estimated each item model’s out-of-sample mean squared error (MSE). The item predictions were clipped (0–3) and aggregated over the items each participant completed (without imputing missing trials) using normalized inverse-MSE reliability weights, and linearly rescaled around the training-fold mean to compensate for ridge shrinkage. Predictions from both pathways were averaged equally (0.5 / 0.5), linearly calibrated to match the training-fold observed score mean and SD, and clipped between 0 and 3.

**Figure 2.**
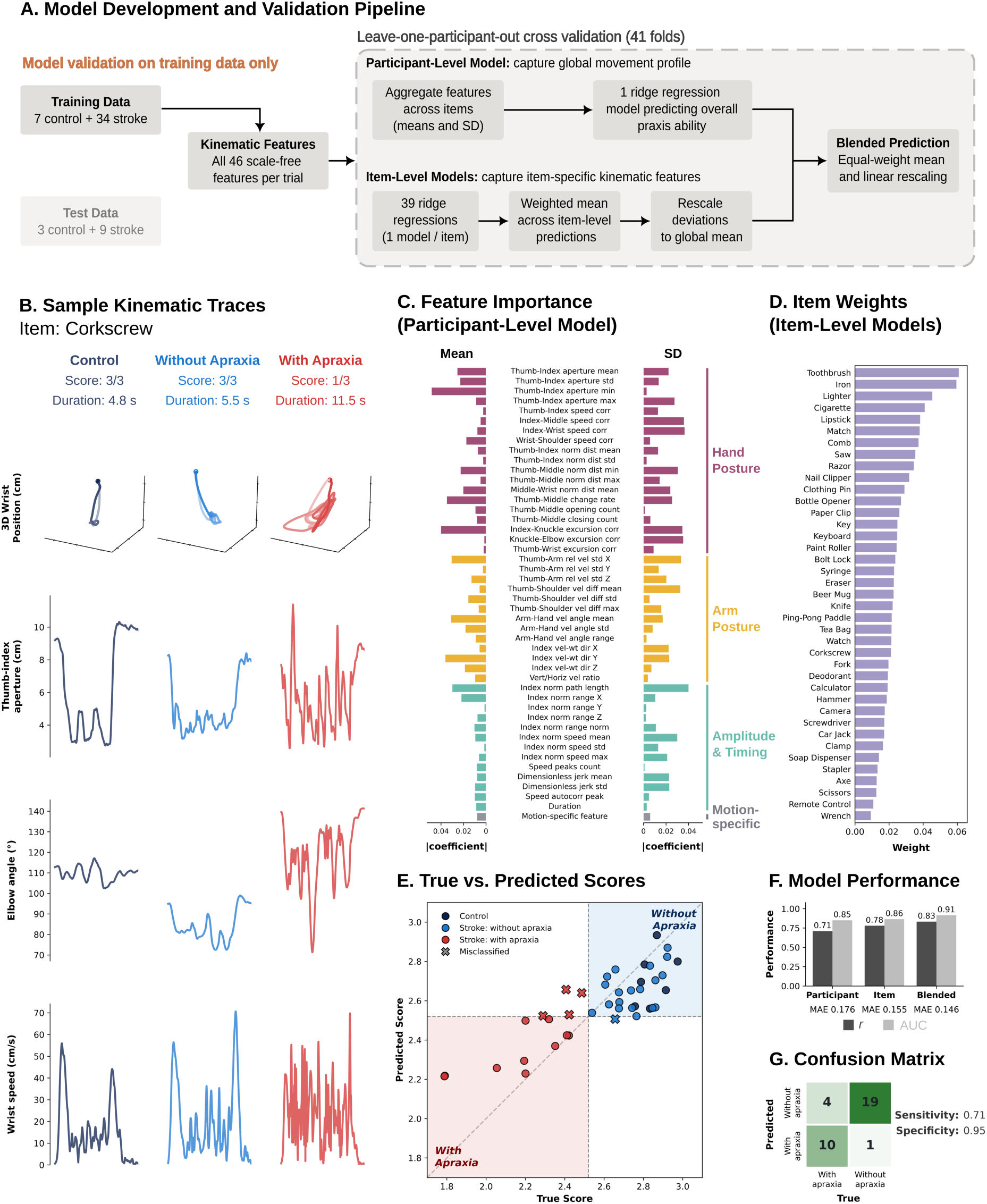
Cross-validated prediction of praxis ability in the training sample (n = 41). (A) Dual-pathway ridge pipeline combining a participant-level model (mean and SD of 46 kinematic features across tools; 92 inputs) and 39 item-level models into an equally weighted blended score. (B) Representative time-normalized corkscrew pantomime kinematics for a healthy control, a stroke patient without apraxia, and a stroke patient with apraxia (3D wrist path with open-circle onset, thumb-index aperture, elbow angle, and wrist speed). (C) Mean absolute standardized coefficients from the participant-level model across 41 leave-one-participant-out (LOPO) folds (mean on left, SD on right), colored by rubric family. (D) Normalized inverse-MSE reliability weights across the 39 item-level models. (E) Predicted versus observed praxis scores (dashed lines = 2.52 cutoff; crosses = misclassified stroke patients). (F) Continuous (r, MAE) and stroke-only diagnostic (AUC; n = 34) performance by pathway. (G) Stroke classification confusion matrix at the 2.52 cutoff.

Continuous agreement between predicted and observed praxis scores was quantified across all participants in each split via Pearson correlation (r) and mean absolute error (MAE). Apraxia classification was evaluated among stroke patients only (controls excluded) via area under the receiver operating characteristic curve (AUC) and sensitivity and specificity at the 2.52 normative cutoff.

## Results

### Manually coded praxis performance

Across the 53 participants pantomiming 39 tools (Figure 1A,B), healthy controls (mean ± SD = 2.83 ± 0.11; n = 10) demonstrated high praxis scores comparable to stroke patients without apraxia (2.74 ± 0.11; n = 26), whereas stroke patients with apraxia formed a lower-scoring group by definition (<2.52 cutoff; 2.25 ± 0.21; n = 17; Figure 1C). Deficits in apraxia were driven primarily by errors in hand posture (0.55 ± 0.15 vs 0.91 ± 0.09 in controls and 0.86 ± 0.06 in non-apraxic stroke; Figure 1D). We observed smaller reductions in arm posture and trajectory (0.82 ± 0.10 vs 0.96 ± 0.03 and 0.93 ± 0.05) and movement amplitude and timing (0.88 ± 0.07 vs 0.96 ± 0.02 and 0.94 ± 0.04), where both controls and non-apraxic stroke patients approached ceiling.

Among patients with apraxia, mean item scores ranged from 1.59 to 2.68. Items with the lowest performance were the scissors (1.59), car jack (1.67), and clamp (1.73). The highest performance was observed on the key (2.68), clothing pin (2.63), and cigarette (2.63) (Figure 1E). Quantifying single-item discrimination between stroke patients with and without apraxia (n = 43; controls excluded) yielded a mean manual AUC of 0.70 (range 0.50–0.82; Figure 1F). Lipstick (0.82), syringe (0.82), and nail clipper (0.81) were the items that best separated the stroke groups, whereas beer mug (0.50), paper clip (0.57), and clothing pin (0.59) showed the weakest discrimination.

### Predicting manually coded praxis ability from kinematics

#### Model validation on training data

In the training cohort (n = 41: 7 controls, 34 stroke), time-series kinematics showed pronounced group differences in 3D wrist trajectories, thumb-index aperture, elbow angle, and wrist speed (Figure 2A,B). In the participant-level pathway (92 predictors: cross-item mean and SD of all 46 features), hand posture features accounted for the largest share of total absolute standardized weight (46.5% across 19 features), followed by arm posture and trajectory (29.5% across 13 features), amplitude and timing (23.0% across 13 features), and the motion-specific feature (1.0%). Combining |β| across mean and SD terms, the 8 highest-weighted features were index-knuckle excursion correlation (|β| = 0.075), normalized index path length (|β| = 0.070), thumb-to-arm relative velocity variability (|β| = 0.064), thumb-middle aperture change rate (|β| = 0.060), velocity-weighted movement direction (|β| = 0.059), minimum thumb-middle distance (|β| = 0.053), minimum thumb-index aperture (|β| = 0.051), and mean arm-hand velocity angle (|β| = 0.048) (Figure 2C). Signed standardized coefficients (where higher scores indicate better praxis) showed that nearly all leading predictors carried negative weights on both their cross-item mean and SD. These predictors included normalized index path length (mean β = −0.030, SD β = −0.040), thumb-to-arm relative velocity variability (mean β = −0.031, SD β = −0.034), thumb-middle aperture change rate (mean β = −0.035, SD β = −0.026), velocity-weighted movement direction (mean β = −0.036, SD β = −0.023), minimum thumb-index aperture (mean β = −0.048, SD β = −0.002), and mean arm-hand velocity angle (mean β = −0.031, SD β = −0.017), indicating that more circuitous or multi-attempt trajectories and greater cross-tool kinematic inconsistency predicted lower praxis scores. Conversely, index-knuckle excursion correlation paired a negative mean weight (mean β = −0.040) with a positive cross-item variability weight (SD β = +0.035; see also minimum thumb-middle distance, mean β = +0.023, SD β = +0.031), indicating that rigid average finger-knuckle coupling predicted apraxia whereas flexible modulation of hand posture across tools predicted higher praxis scores.

In the item-level pathway, the most reliably predicted tools (largest inverse-MSE weights) were the toothbrush, iron, and lighter (Figure 2D). Item reliability weights were unrelated to manual item AUCs (r = 0.10) and not significantly correlated with single-item kinematic AUCs across the 34 training stroke patients (range 0.27–0.89, mean = 0.60; r = 0.23, P = .16), but correlated significantly with within-item continuous prediction accuracy across the 41 training participants (r = 0.41, P = .010). Thus, the item-level pathway weighted tools by continuous score predictability rather than group separation. Mechanically complex items such as the clamp (kinematic AUC = 0.89, weight = 1.7%) and scissors (kinematic AUC = 0.78, weight = 1.3%) separated stroke groups strongly from kinematics but were predicted less precisely, whereas consistently executed items such as the toothbrush carried high weight (6.1%) despite modest separation (kinematic AUC = 0.56). Items such as the iron were both precisely predicted and discriminating (weight = 6.0%, kinematic AUC = 0.82).

Under LOPO cross-validation in the training sample, equally blended predictions closely agreed with observed manual scores (r = 0.83, MAE = 0.15; Figure 2E). The blended model outperformed both the participant-level model (r = 0.71, MAE = 0.18, AUC = 0.85) and item-level models (r = 0.78, MAE = 0.16, AUC = 0.86) alone, and yielded the highest apraxia discrimination among training stroke patients (AUC = 0.91; Figure 2F). At the 2.52 threshold, classification sensitivity was 0.71 (10/14 apraxic patients) and specificity was 0.95 (19/20 non-apraxic patients; Figure 2G).

When applied to the untouched held-out test set (n = 12: 3 controls, 6 non-apraxic stroke, 3 apraxic stroke; Figure 3A), predicted praxis scores generalized well and remained strongly correlated with observed scores (r = 0.78, MAE = 0.12; Figure 3B). The blended model achieved slightly higher continuous accuracy than the participant-level model alone (r = 0.76, MAE = 0.13), and both substantially outperformed item-level predictions alone (r = 0.48, MAE = 0.16, AUC = 0.72; Figure 3C). Among held-out stroke patients (n = 9), the blended model achieved AUC = 0.89, sensitivity = 0.67 (2/3 apraxic patients), and specificity = 1.00 (6/6 non-apraxic patients; Figure 3D), whereas the participant-level model alone achieved perfect separation (AUC = 1.00, sensitivity = 1.00 [3/3], specificity = 1.00 [6/6]).

**Figure 3.**
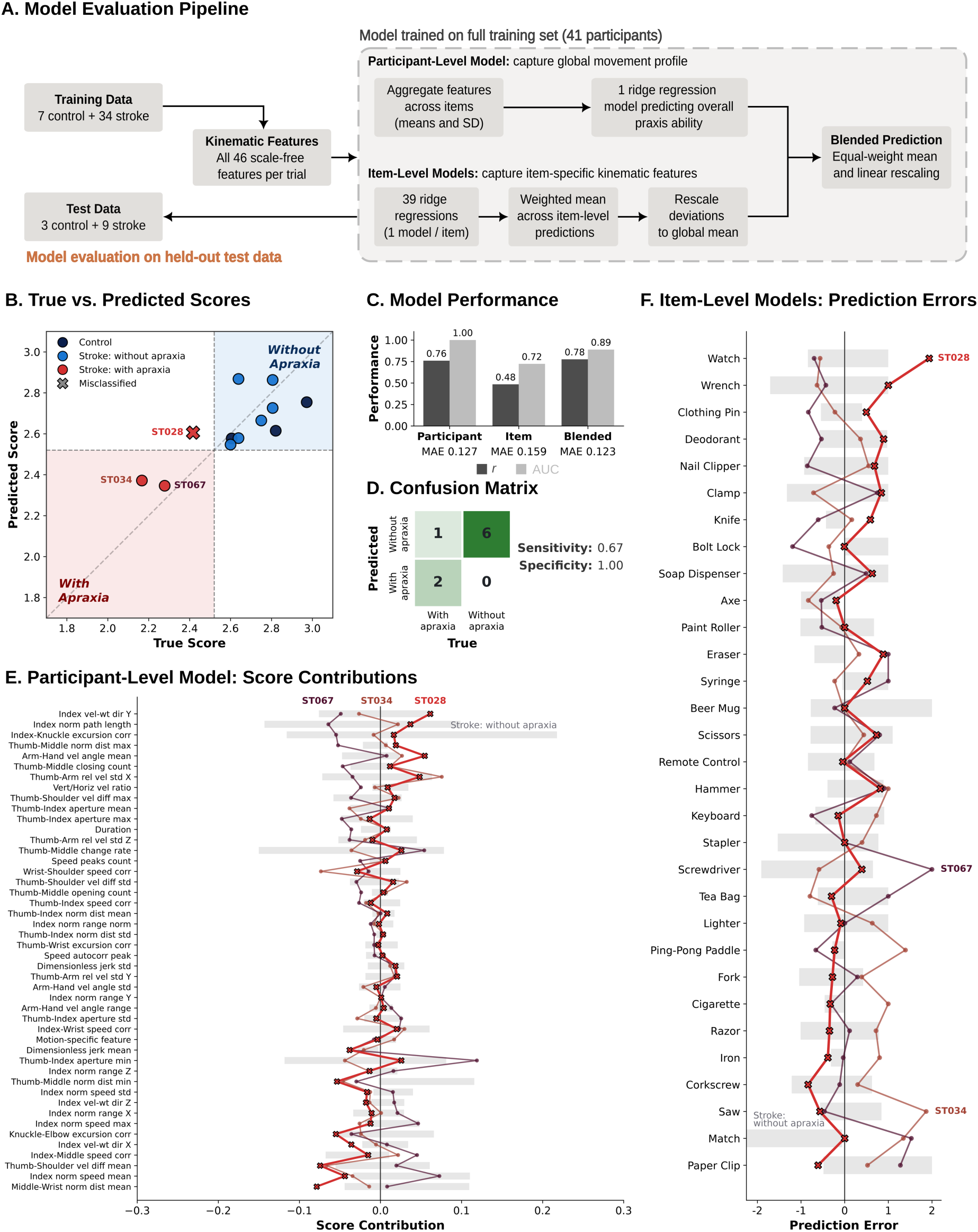
Out-of-sample evaluation on the held-out test set (n = 12). (A) Fixed model trained on n = 41 applied to n = 12 untouched test participants (3 controls, 9 stroke). (B) Predicted versus observed praxis scores (dashed lines = 2.52 cutoff; ST034 and ST067 correctly classified, borderline ST028 missed by blend). (C) Pathway and blended performance (AUC over n = 9 stroke patients). (D) Stroke confusion matrix at the 2.52 cutoff. (E) Summed mean + SD feature contributions to participant-level predictions (training intercept = 2.59) and (F) per-item prediction errors (predicted minus observed) for the 3 held-out apraxic patients; gray bands span held-out non-apraxic stroke patients (n = 6), ordered by ST028 minus the mean of ST034 and ST067.

Comparing pathways explained why two held-out apraxic patients (ST034, observed = 2.17; ST067, observed = 2.28) were correctly classified by the blended model whereas the mildest apraxic patient (ST028, observed = 2.42) was missed by the blend but detected by the participant-level pathway. Decomposing participant-level predictions relative to the training mean (intercept = 2.59; Figure 3E) showed negative net feature contributions for all 3 apraxic patients: −0.314 for ST034 (prediction = 2.28), −0.182 for ST067 (prediction = 2.41), and −0.101 for ST028 (prediction = 2.49, driven by cross-trial kinematic variability [−0.143] despite near-typical mean kinematics [+0.042]), placing all 3 below the 2.52 threshold. By contrast, item-level predictions systematically overrated all 3 apraxic patients (mean item errors: +0.29 for ST028 [calibrated item prediction = 2.76], +0.32 for ST034, and +0.09 for ST067; Figure 3F), pulling ST028’s blended score (2.61) above 2.52.

#### Redeveloping model on complete sample

Refitting and cross-validating the pipeline across all 53 participants confirmed strong weight stability (Figure 4A). Standardized participant-level weights across the 46 features agreed closely between n = 41 and N = 53 (r = 0.87, Spearman ρ = 0.88; Figure 4B), with nearly identical category shares: hand posture 46.1% (vs 46.5% in training), arm posture and trajectory 28.3% (vs 29.5%), amplitude and timing 24.7% (vs 23.0%), and motion-specific 0.9% (vs 1.0%). Seven of the 8 highest-weighted training features remained among the top 8 in the full cohort: velocity-weighted index movement direction (4.2% to 5.1%), normalized index path length (5.0% to 4.8%), thumb-middle aperture change rate (4.3% to 4.2%), mean arm-hand velocity angle (3.5% to 3.9%), thumb-to-arm relative velocity variability (4.6% to 3.8%), index-knuckle excursion correlation (5.4% to 3.4%), and minimum thumb-middle distance (3.8% to 3.2%). Item reliability weights were likewise preserved (r = 0.82; Figure 4C). Toothbrush (6.1% to 4.3%), iron (6.0% to 7.6%), and lighter (4.5% to 3.9%) all remained among the 4 highest-weighted tools, while the remaining 36 items shifted on average by 0.02 ± 0.60% (mean absolute change = 0.43 ± 0.40%). Under full-sample LOPO cross-validation, blended predictions strongly matched observed scores (r = 0.87, MAE = 0.13; Figure 4D), outperforming participant-level (r = 0.76, MAE = 0.15, AUC = 0.90) and item-level (r = 0.77, MAE = 0.16, AUC = 0.88) models alone, with stroke-only AUC = 0.95, sensitivity = 0.82 (14/17), and specificity = 0.92 (24/26) (Figure 4E,F).

**Figure 4.**
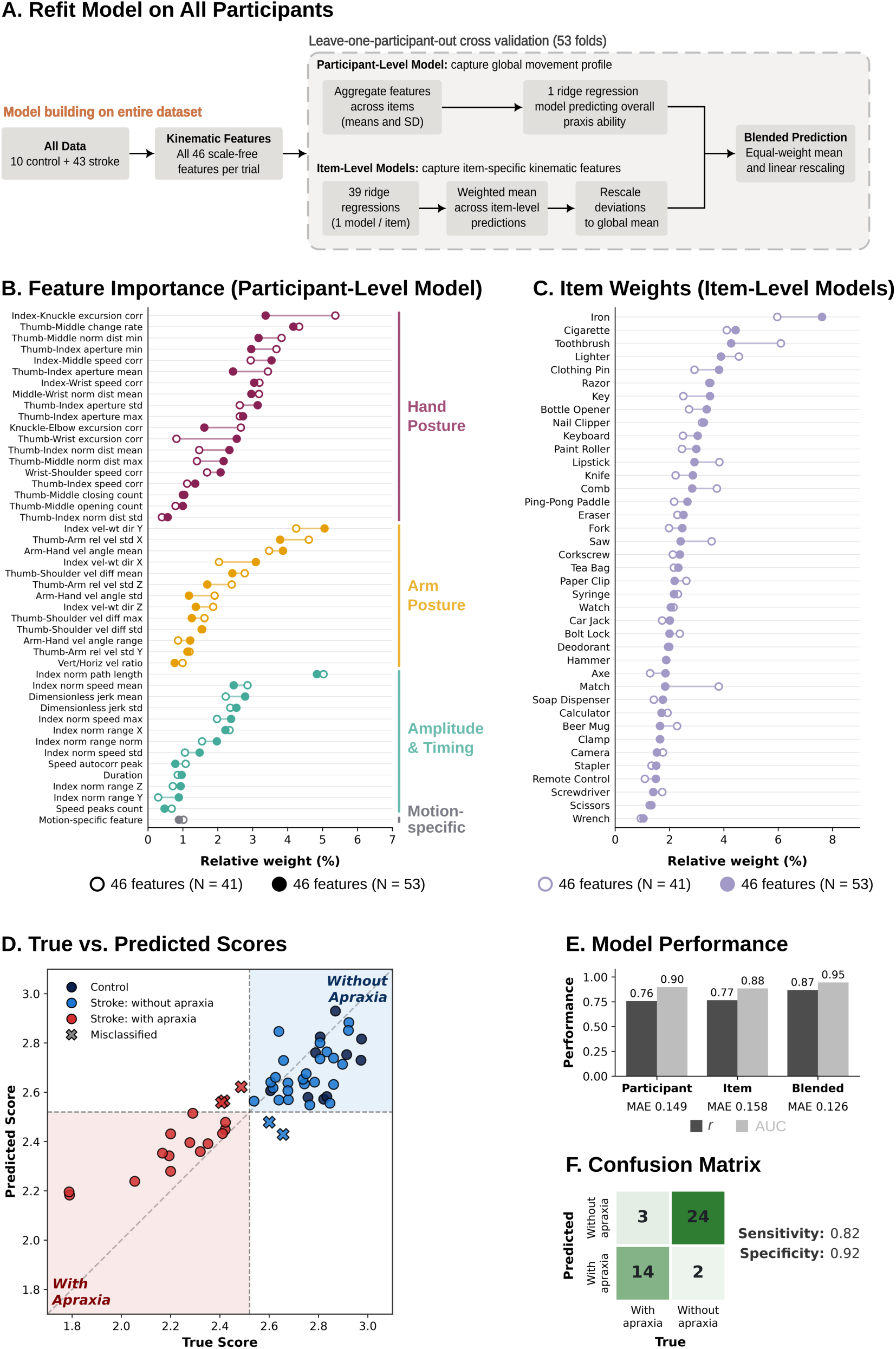
Full-sample parameter stability and LOPO cross-validation (N = 53). (A) Complete pipeline refitted under LOPO cross-validation across all 53 participants. Comparison of (B) participant-level feature weight shares (% of total |β|) and (C) normalized item-level model weights (%) between the training (n = 41, open circles) and full-sample (N = 53, filled circles) fits. (D) Predicted versus observed praxis scores across all 53 participants. (E) Pathway and blended performance and (F) stroke-only confusion matrix (n = 43) at the 2.52 cutoff.

## Discussion

In this study, we evaluated whether upper-limb kinematics recorded during tool-use pantomime can predict manually coded praxis scores and identify limb apraxia in individual stroke patients. By blending predictions from each participant’s aggregate kinematic profile (mean and cross-tool variability) across a 39-tool battery with predictions from tool-specific regression models, our framework accurately predicted manual praxis scores under cross-validation and showed encouraging discrimination between stroke patients with and without apraxia in an independent held-out sample. Limb apraxia frequently goes untested after stroke, due in part to the time-consuming nature of established assessments^12^. Demonstrating that pantomime kinematics carry sufficient information to predict expert praxis scores in unseen patients provides a proof of concept that praxis coding can be automated and quantified at a scale that manual video scoring does not permit.

Across validation and held-out testing, blending participant-level and item-level pathways improved overall continuous agreement, while misclassified stroke patients clustered near the diagnostic threshold. All but 1 misclassified patient across the training and held-out cohorts had manually coded scores within 0.14 points of the 2.52 cutoff. Disagreements within this narrow border zone are comparable to expected intra- or inter-rater variability when human coders score borderline gestures twice. Notably, in the held-out cohort, the participant-level pathway alone achieved comparable continuous accuracy and perfect diagnostic separation (identifying all 3 apraxic patients, including borderline patient ST028 via elevated cross-trial kinematic variability), whereas the item-level pathway generalized less strongly and systematically overrated apraxic item scores. Because the held-out stroke cohort was small (9 patients, including 3 with apraxia), these findings warrant cautious interpretation; nonetheless, they suggest that aggregate kinematic profiles across a tool battery generalize more reliably than tool-by-tool predictions fitted to limited per-item sample sizes and merit testing in larger independent cohorts.

Predictions from individual tools generalized less reliably in part because tools are not interchangeable in what they reveal about praxis. Manual single-item AUCs spanned chance to strong separation (0.50–0.82), yet item-level model weights tracked within-item continuous predictability (r = 0.41) and lower between-participant score variance (r = −0.62) rather than manual (r = 0.10) or kinematic (r = 0.23) group-separation AUC. Action selection and sequencing demands increase with mechanical complexity^3^, and because apraxia is heterogeneous across lesion sites and severities, spatial and temporal movement errors vary across individuals^15^. Consequently, patients performing poorly on mechanically complex tools (e.g., clamp, scissors, wrench) need not fail in the same kinematic manner, making continuous score mappings less stable per item even when group separation is strong, whereas simpler, consistently executed gestures (e.g., toothbrush, iron) provide stable baseline calibration. Although prior studies established kinematic differences in apraxia during isolated tasks (such as slicing^19,20^, grasping a glass^28^, sawing^15^, scooping with a ladle^22^, and hammering^23^), our results indicate that no single tool captures apraxic impairments across an entire cohort, reinforcing recommendations that praxis batteries sample diverse actions^1^. Characterizing tool-specific kinematic signatures will require larger trial counts per item; at the same time, routine clinical screening likely does not require all 39 tools. Pruning poorly discriminating items (e.g., beer mug, paper clip, clothing pin) while retaining a compact subset pairing reliable kinematic predictability with strong apraxia discrimination (e.g., iron, lipstick, nail clipper) alongside mechanically demanding items (e.g., clamp, corkscrew) offers a practical starting point for a shorter clinical battery.

Standardized weights across all 46 features consistently highlighted distal hand configuration and arm-hand coordination as primary predictors of praxis ability. Across both training and full-sample fits, hand posture features accounted for ∼46% of participant-level weight, consistent with behavioral evidence that hand posture is particularly sensitive to action selection demands^29,30^. Leading hand predictors (index-knuckle excursion coupling, minimum and cross-trial thumb-index aperture, and thumb-middle aperture modulation) align closely with prior pantomime kinematics^20,28^, including disrupted thumb-index grip scaling during pantomimed prehension after left-hemisphere damage^28^. Likewise, strong weights on thumb-to-arm relative velocity variability, arm-hand velocity synergy angle, velocity-weighted movement direction, normalized index path length, and dimensionless jerk parallel known inter-joint coordination deficits, altered movement planes, and irregular multi-peaked velocity profiles in apraxia^15,20,23^. Signed coefficients further clarified the motor signature. Negative weights on both mean and cross-item SD of path length, relative limb velocity, and aperture rates indicate that prolonged, multi-attempt trajectories and trial-to-trial inconsistency signal poorer praxis, consistent with *conduite d’approche*, characterized by successive self-corrective approximations toward the target gesture^31,32^. Conversely, negative mean but positive cross-item SD weights on index-knuckle coupling indicate that healthy praxis involves individuated, tool-adaptive hand shaping rather than stereotypic en-bloc finger motion. Notably, this distal prominence mirrors manual coding, where hand posture showed the largest apraxic deficit relative to controls.

Several limitations should be noted. First, our model was trained to reproduce human binary-derived ratings, which may not capture all kinematic dimensions that best characterize apraxia, and content-error trials were excluded (7 trials), meaning flagrant semantic tool substitutions are not targeted. Second, while hand-length normalization and within-trial trajectory z-scoring provided essential invariance to body size and sensor-mounting offsets across sessions, within-trial z-scoring attenuates absolute excursion scale and may reduce sensitivity to gross amplitude errors. Although consensus on an ideal theoretical gold standard aligned with frontoparietotemporal action-selection models continues to evolve^3^, our kinematic weights and prior behavioral work^29,30^ converge strongly on the hand. Testing whether a simplified model restricted to hand-focused features (such as the top 8 predictors identified here) and a reduced tool set preserves diagnostic sensitivity and specificity is a concrete next step. Markerless computer-vision motion capture offers a promising vehicle for clinical deployment, with recent advances quantifying upper-limb impairments beyond coarse ordinal scales^33^ and proposed frameworks for apraxia^34^. Validated markerless hand-tracking pipelines^35^ can capture multi-joint hand and arm kinematics from video at finer anatomical resolution than 4 wired hand sensors without setup burden, enabling scalable clinical recording and testing whether continuous kinematic measures predict everyday functional independence beyond conventional praxis scores.

## Conclusions

Upper-limb kinematics recorded during tool-use pantomime across a multi-tool battery accurately predicted manually coded praxis scores and discriminated chronic left-hemisphere stroke patients with apraxia from those without apraxia. Combining participant-level and item-level regularized modeling across 46 scale-free features demonstrated that distal hand configuration and arm-hand coordination reliably capture expert clinical ratings while underscoring the generalizability of participant-level repertoire summaries. Because clinical testing time is limited, validating whether a compact, hand-focused feature set and shorter tool battery maintain diagnostic accuracy in larger independent cohorts will be key to clinical translation.

## Data Availability

All de-identified kinematic data and analysis code needed to reproduce the results and figures of this manuscript are publicly available at https://github.com/neural-control-and-computation-lab/tool-pantomime-paper, with an interactive browser-based companion explorer at https://neural-control-and-computation-lab.github.io/tool-pantomime-paper/.

https://neural-control-and-computation-lab.github.io/tool-pantomime-paper/

## Acknowledgments

We are grateful to John Yates and Rand Williamson for their support in recruitment, acquisition, and manual apraxia coding.

## Author Contributions

Conceived and designed research: DMM, LJB, ALW, JAM. Performed experiments: LJB, ALW. Analyzed data: DMM, JAM. Interpreted results of experiments: DMM, LJB, ALW, JAM. Prepared figures: DMM, JAM. Drafted manuscript: DMM, JAM. Edited and revised the manuscript: DMM, LJB, ALW, JAM. Approved final version of the manuscript: DMM, LJB, ALW, JAM.

## Statements and Declarations

### Ethical Considerations and Consent to Participate

All participants provided written informed consent prior to data collection, and all experimental procedures were approved by the Institutional Review Board of Thomas Jefferson University.

### Data and Code Availability

All de-identified kinematic data and analysis code needed to reproduce the results and figures of this manuscript are publicly available at github.com/neural-control-and-computation-lab/tool-pantomime-paper, with an interactive browser-based companion explorer at neural-control-and-computation-lab.github.io/tool-pantomime-paper.

### AI Use Disclosure

Large language models (LLMs) were used to assist with generating some of the analyses and revising the manuscript text. All analyses, results, and text were reviewed and verified by the authors, who take full responsibility for the content of the manuscript.

## Supplemental Material

### 1. Kinematic Signal Preprocessing and Trial Exclusion Criteria

Participants wore 8 six-degree-of-freedom electromagnetic sensors (trakSTAR 3D tracking system, Northern Digital Inc./Ascension Technology Corp., operating via 2 synchronized 4-sensor units). Six sensors were positioned on the ipsilesional left upper limb over the thumb tip, index fingertip, middle fingertip, base of the second metacarpophalangeal joint (knuckle), dorsal wrist midpoint, and elbow (olecranon process), and the remaining 2 sensors were placed over the left and right acromial processes. Twenty-four 3D position channels were acquired at an effective sampling rate of 416.7 Hz (3 pose updates per ∼138.9 Hz full 3-axis transmitter cycle; nominal 140 Hz measurement rate).

Position trajectories were smoothed with a dual-pass, zero-phase 2nd-order Butterworth low-pass filter (10 Hz cutoff) and linearly interpolated to 100 Hz. Three-dimensional landmark velocities were computed at 100 Hz as the temporal gradient of smoothed position via central differences (yielding 48 kinematic channels: 3D position and velocity across 8 landmarks). To remove pre-movement idle periods, trial onset was defined using the L2 norm of wrist velocity (wrist speed) as the first sample at which wrist speed exceeded its mean over the initial 0.5 s of the recording by at least 2 standard deviations and remained above that threshold for at least 0.25 s. Within each trimmed 100 Hz trial, each landmark’s 3D position and 3D velocity channels were z-scored per axis across time to capture scale-free multi-joint coordination, velocity synergy angles, directional polarity, and movement smoothness, while retaining unstandardized physical 3D positions to preserve grasp geometry. Both the physical and standardized time series were decimated by a factor of 15 (retaining every 15th sample) from 100 Hz to 6.67 Hz (0.15 s sampling interval) prior to feature extraction. Physical 3D hand distances were normalized by each participant’s within-trial median wrist-to-knuckle (second metacarpophalangeal joint) hand length.

Across the 55 participant-sessions (2,145 possible trials at 39 items per session, including 2 separate-day sessions for 2 stroke patients with apraxia), 154 trials were excluded during motion-capture preprocessing due to missing or incomplete recordings, within-session item repetitions, missing manual score entries, or tracking artifacts (21 healthy control, 70 non-apraxic stroke, and 63 apraxic stroke trials), leaving 1,991 recorded trials. Prior to statistical modeling, an additional 41 trials were excluded, comprising 34 unscorable trials lacking a valid left-hand gesture (6 control, 14 non-apraxic stroke, and 14 apraxic stroke) and 7 trials with manual content errors (1 control, 6 non-apraxic stroke, and 0 apraxic stroke). In total, 1,950 trials were analyzed across the 53 participants (362 control, 924 non-apraxic stroke, and 664 apraxic stroke trials).

### 2. Complete Specification of the 46 Scale-Free Kinematic Features

From each preprocessed (6.67 Hz) trial, 46 scalar kinematic features were extracted to align with the manual coding rubric components:

#### Hand Posture and Distal Individuation (Features 1–19; 19 features)

(1–4) Hand-length-normalized physical 3D thumb-index grasp aperture mean, SD, minimum, and maximum; (5–8) pairwise Pearson correlations of 3D z-normalized landmark speeds across thumb-index, index-middle, index-wrist, and wrist–left-shoulder pairs; (9–10) within-trial z-standardized 3D thumb-index inter-landmark distance mean and SD; (11–12) z-standardized 3D thumb-middle distance minimum and maximum; (13) z-standardized 3D middle-wrist distance mean; (14–16) mean absolute frame-to-frame change rate and counts of opening (Δ > 0) and closing (Δ < 0) intervals for z-standardized thumb-middle distance; and (17–19) Pearson correlations of 3D z-standardized radial excursion norms across index-knuckle, knuckle-elbow, and thumb-wrist pairs.

#### Arm Posture and Trajectory Coordination (Features 20–32; 13 features)

Features were referenced to the ipsilateral left shoulder and vertical Z axis: (20–22) SD along X, Y, and Z of z-normalized thumb velocity relative to the midpoint of wrist and left-shoulder velocity; (23–25) mean, SD, and maximum 3D Euclidean norm of z-normalized thumb-minus-left-shoulder velocity decoupling; (26–28) mean, SD, and range of the 3D velocity synergy angle (in radians) between the left-shoulder-to-middle-finger and middle-finger-to-thumb z-normalized velocity vectors; (29–31) unit-normalized speed-weighted mean z-normalized index movement direction components along X, Y, and Z; and (32) ratio of cumulative vertical (|Z|) to horizontal (√(X² + Y²)) z-normalized index velocity.

#### Movement Amplitude, Smoothness, and Timing (Features 33–45; 13 features)

Features were computed on the index fingertip: (33) cumulative 3D path length of z-standardized position; (34–37) z-standardized workspace range along X, Y, and Z and the 3D range Euclidean norm; (38–40) mean, SD, and maximum 3D z-normalized index speed; (41) local peak count in 3-point moving-average smoothed z-normalized index speed; (42–43) mean and SD of dimensionless finite-difference 3D index jerk norm; (44) primary non-zero-lag autocorrelation peak height of z-normalized index speed (lags 2–19 frames); and (45) post-onset movement duration in seconds.

#### Tool-Specific Motion Feature (Feature 46; 1 feature)

Assigned according to each tool’s primary kinematic class, this feature captured cumulative 3D angular rotation of the thumb-to-index vector for rotating/twisting tools (e.g., screwdriver, corkscrew, bolt lock, wrench); peak downward (−Z) z-normalized index velocity magnitude for vertical-striking tools (e.g., hammer, axe); peak hand-length-normalized vertical wrist height relative to the left shoulder for lifting-to-face tools (e.g., beer mug, toothbrush, fork, razor); maximum fingertip (thumb or index) z-normalized speed for pressing/poking tools; cumulative absolute change in hand-length-normalized thumb-index aperture for pinching tools (e.g., paper clip, clothing pin, nail clipper); and mean z-normalized index speed for all remaining tools.

### 3. Dual-Pathway Ridge Architecture, Nested Cross-Validation, and Score Calibration

In the participant-level pathway, the cross-item mean and SD of each of the 46 features were concatenated (92 inputs per participant), z-standardized across training-fold participants, and entered into an L2 ridge regression (regularization parameter α = 10 fixed a priori) predicting overall manual praxis score (ŝ_part_, clipped to [0, 3]).

In the item-level pathway, 39 separate L2 ridge regressions (1 per tool; α = 10 fixed a priori; 46 predictors z-standardized across training-fold participants) predicted item-level praxis scores (ŷ_i_, clipped to [0, 3]). Within each outer leave-one-participant-out (LOPO) training fold, an inner 5-fold cross-validation estimated the out-of-sample mean squared error (MSE_i_) of each item’s ridge model. To weight more reliably predicted tools more heavily when aggregating across the subset of items I_p_ completed by participant p (without imputing missing items), unnormalized inverse-MSE reliability weights w̃_i_ (bounded by 0.01 as MSE_i_ → 0; Equation S1) were normalized across the 39 items (Equation S2) and applied to compute each participant’s weighted item-level prediction ŝ_item,raw_ (Equation S3):

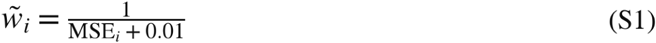

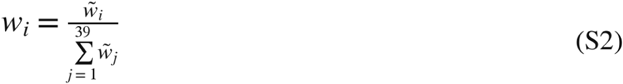

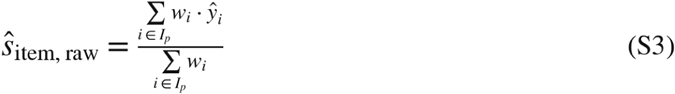

Because L2 regularization shrinks item-level predictions toward the global training-fold mean score ȳ and reduces classification sensitivity at diagnostic cutoffs, deviations of ŝ_item,raw_ from ȳ were linearly rescaled (Equation S4), where the gain parameter k (range 0.34–0.42 across training folds, mean = 0.38) was fitted strictly within each training fold by minimizing MSE against observed participant praxis scores (clipped to [0, 3]):

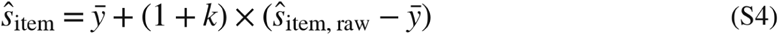

Participant-level (ŝ_part_) and calibrated item-level (ŝ_item_) predictions were then combined via an unweighted average (Equation S5). Because averaging two imperfectly correlated estimators narrows variance relative to observed scores, a final linear variance-matching calibration (Equation S6) set slope a equal to the ratio of observed-to-blended SDs and intercept c so that the rescaled training-fold mean equaled the observed training-fold mean. Final predictions ŝ_final_ were clipped to [0, 3]:

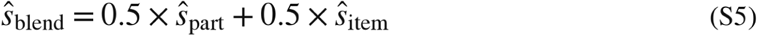

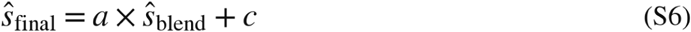

